# Dual band-stop eyewear targeting melanopsin preserves evening melatonin, advances sleep timing, and extends sleep: a randomized, placebo- and active-controlled crossover trial under real-world domestic lighting

**DOI:** 10.64898/2026.12.23.26371319

**Authors:** Coralie Barrau, Alexandre Rouen, Julie Dubois, Damien Léger

**Affiliations:** Neuroscience and Medical Research Center, EssilorLuxottica, Paris, France; Université Paris Cité, VIFASOM (UMR Vigilance Fatigue Sommeil et Santé Publique), Paris, France; AP-HP, Hôtel-Dieu, Centre du Sommeil et de la Vigilance, Paris, France

**Keywords:** melatonin, circadian rhythm, light, melanopsin, spectral filtering, actigraphy, sleep timing, eyeglasses

## Abstract

**Study Objectives:** Broadband dark-orange lenses, which block virtually all (>99%) blue and green light below 530 nm, reduce evening melatonin suppression but transmit only 46% of visible light and severely distort color, limiting everyday use; evidence is mostly laboratory-based. We tested whether a dual band-stop filter targeting melanopsin’s peak (∼480 nm) and proposed bistable (∼590 nm) sensitivity ranges provides similar benefits with near-normal vision under real-world domestic lighting.

**Methods:** In this randomized crossover trial, 56 healthy young adults wore eyewear at home for 4 hours before bedtime, for three 7-day periods (7-day washouts): clear lenses (placebo), dual band-stop lenses (45%/56% transmittance at 470-500/570-600 nm; 70% luminous transmittance), and dark-orange lenses (positive control). Clear/dual band-stop order was randomized; dark-orange came last. Primary outcome: actigraphic L5 onset (least-active 5 hours). Secondary outcomes: total sleep time, evening salivary melatonin, subjective sleep quality, and visual experience.

**Results:** Versus clear lenses, dual band-stop lenses advanced L5 onset by 25 minutes (95% CI 22-28), increased total sleep time by 28 minutes (95% CI 18-38) and bedtime melatonin (difference 5.4 pg/mL, 95% CI 4.2-6.6; all p < .001), and improved perceived sleep quality (p = .002). Melatonin and total sleep time did not differ from dark-orange lenses (L5 onset within 4 minutes), but dual band-stop lenses were rated higher for visual comfort, color perception and aesthetics (all p < .001).

**Conclusions:** Selectively filtering two melanopsin-relevant bands, rather than blocking all light below 530 nm, may offer a well-tolerated, source-independent way to limit circadian disruption from evening light.

**Clinical Trial Registration:** French National Agency for Medicines and Health Products Safety (ANSM), ID-RCB 2017-A00079-44 (registered July 4, 2017); ClinicalTrials.gov, Evening Glasses Filtering Blue-Cyan and Amber Light and Sleep in Healthy Adults Using Screens at Home (ACTEVE 2), https://clinicaltrials.gov/study/NCT08003905, NCT08003905 (registered retrospectively).

**Statement of Significance:** Evening exposure to domestic lighting and screens is a pervasive, modifiable cause of circadian delay and curtailed sleep. The best-validated optical countermeasure, broadband dark-orange lenses, achieves circadian protection only by removing all blue and much green light, which limits everyday use. This work introduces a different principle: attenuating two discrete spectral bands matched to melanopsin, the photopigment conveying light information to the circadian clock, while sparing most of the light used for vision. Demonstrating efficacy under real-world domestic lighting moves spectral circadian protection from the laboratory toward clinical practice. Future work should assess long-term benefits and target populations most vulnerable to evening light, such as adolescents and patients with delayed sleep-wake phase disorder.

## Introduction

Sleep is a determinant of physical, cognitive and mental health, and the American Academy of Sleep Medicine has called for its integration into clinical practice and public health policy [1]. Insufficient and irregular sleep are modifiable risk factors for chronic disease and impaired functioning across the lifespan [2]. Delayed sleep timing is particularly common from adolescence through young adulthood, when it is associated with adverse mental, physical, cognitive and behavioral outcomes [3–5]. In college students, irregular and fatigued sleep profiles are associated with higher levels of depression, anxiety and stress [6]. Interventions that protect circadian timing in everyday life, and that people will actually use, are therefore needed.

Evening light is a major and modifiable driver of this problem. Light is the principal synchronizer of the human circadian system [7,8], and evening exposure suppresses melatonin, delays circadian phase and curtails sleep opportunity [9,10]. Exposure has increased with prolonged indoor lighting and the use of LED-lit screens [11], which most adolescents and young adults use in the hour before bedtime [12,13]. An early laboratory study showed that three hours of computer tasks at night with a bright display (45 lx) suppressed salivary melatonin by approximately 33% compared with a dark display (15 lx), although in only seven young men [14], and these findings have since been replicated across age groups and lighting conditions [15–19]. A systematic review and meta-analysis of polysomnographic studies found that the effects of evening light on sleep latency, sleep efficiency and slow-wave sleep depended on light dose and were better predicted by melanopic than by photopic illuminance [20].

These effects are mediated mainly by melanopsin-expressing intrinsically photosensitive retinal ganglion cells (ipRGCs), which project to the suprachiasmatic nuclei and are most sensitive near 480 nm [21–24]; their activation suppresses pineal melatonin secretion and promotes alertness [25,26]. Circadian responses therefore depend on the spectral composition of light rather than on its brightness alone: lowering melanopic irradiance while preserving cone-mediated vision shifts melatonin and sleep [20,27,28]. A second, longer-wavelength sensitivity range near 590 nm has also been proposed, reflecting the bistable nature of melanopsin [29]. This mechanistic framework implies that circadian protection should be achievable by attenuating narrow spectral regions, without removing most of the visible spectrum.

Current optical countermeasures do the opposite. Broadband dark-orange lenses block virtually all (>99%) blue and green light below 530 nm and improve melatonin and sleep outcomes [18,30–32], but they transmit less than half of visible light and severely distort color, which limits their use during ordinary evening activities. Screen-based spectral settings act only on the device and leave ambient domestic lighting unchanged, and their physiological efficacy remains uncertain [10]. Moreover, most evidence comes from small laboratory studies, which may not reflect the variable light environments of real homes [19]. Whether a spectrally selective filter can match the circadian benefit of broadband blocking while preserving near-normal vision has not, to our knowledge, been tested under real-world conditions against both a placebo and an active comparator.

We therefore developed dual band-stop lenses that attenuate two melanopsin-relevant bands (by 55% at 470-500 nm and by 44% at 570-600 nm) while transmitting 70% of visible light. In a crossover trial conducted in participants’ homes, we compared these lenses with clear lenses (placebo) and broadband dark-orange lenses (positive control). We hypothesized that dual band-stop lenses would advance actigraphic sleep timing and preserve evening melatonin relative to clear lenses, with effects similar to dark-orange lenses but with better visual comfort.

## Methods

### Study design

This single-center, randomized, placebo-controlled crossover trial with an additional positive-control period was conducted under real-world home conditions by the Centre du Sommeil et de la Vigilance, Hôtel-Dieu Hospital (AP-HP), Paris, France. After a 1-week habituation period, participants completed three 7-day intervention periods separated by 7-day washouts, for a total duration of 6 weeks (Figure 1). Participants were enrolled from August 2017, lenses were worn in September and October 2017, and the study ended before the return to standard time, so that no clock change occurred during any participant’s protocol. The order of the first two periods, clear lenses (placebo) and dual band-stop lenses, was randomized in a counterbalanced AB/BA sequence. All participants wore dark-orange lenses (positive control) in Period 3, to prevent circadian carryover into the randomized periods and to limit dropout related to the conspicuous appearance of these lenses. The trial is reported according to the CONSORT statement and its extension for randomized crossover trials. Before enrollment, the trial was authorized and registered in the French national database of biomedical research (ID-RCB 2017-A00079-44); it was registered retrospectively at ClinicalTrials.gov (NCT08003905; submitted December 7, 2026).

**Figure 1.**
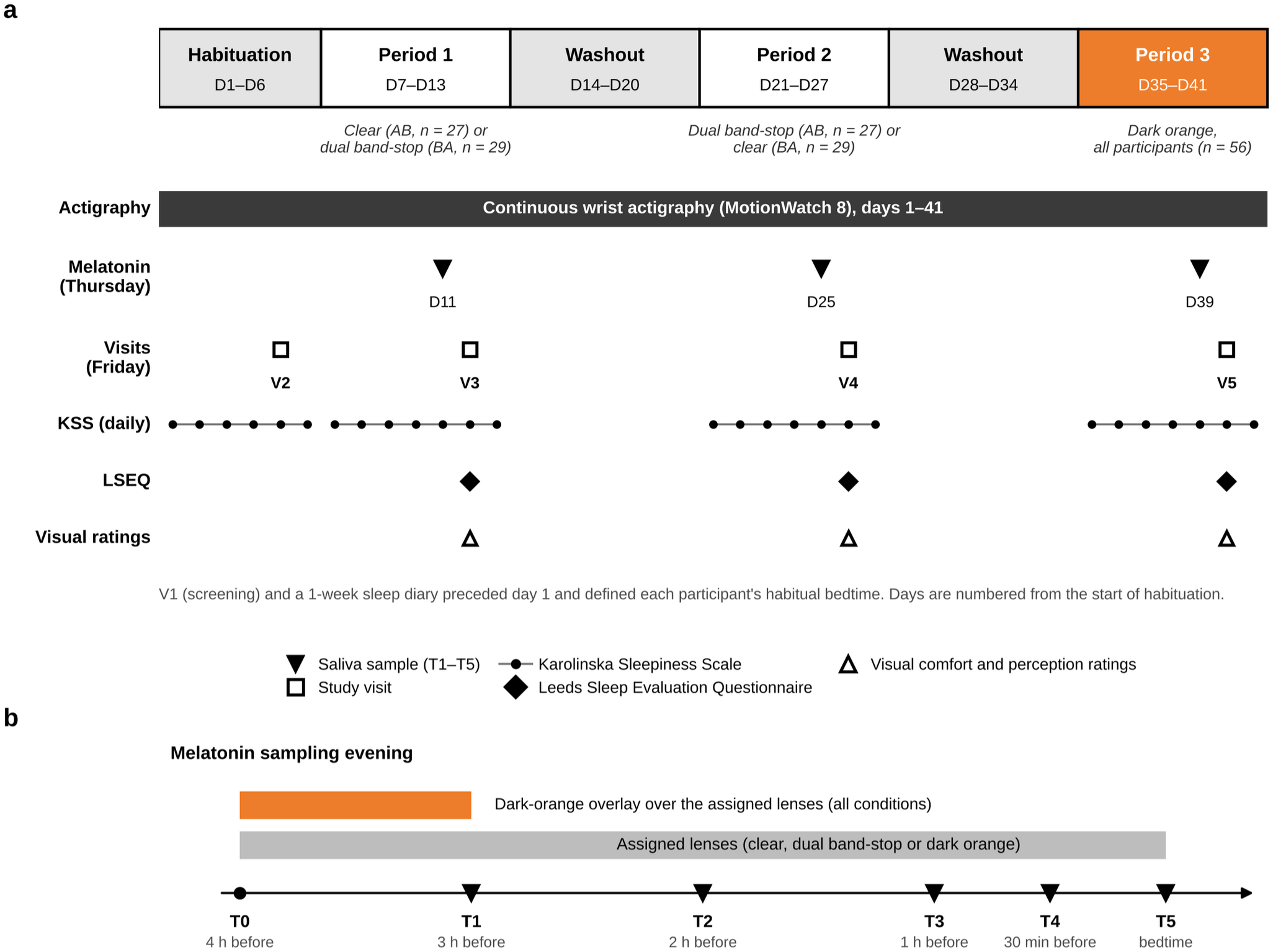
Study design. (a) Timeline of the 6-week protocol: a 1-week habituation period (days 1-6) followed by three 7-day intervention periods (days 7-13, 21-27 and 35-41) separated by 7-day washouts. The order of Periods 1 and 2 was randomized (sequence AB, clear then dual band-stop lenses, n = 27; sequence BA, dual band-stop then clear lenses, n = 29), and all participants wore dark-orange lenses (positive control) in Period 3 (n = 56). Wrist actigraphy was recorded continuously from day 1 to day 41. Saliva was sampled on the Thursday of each intervention period (days 11, 25 and 39), and study visits (V2-V5) took place on Fridays. The Karolinska Sleepiness Scale was completed daily during habituation and the intervention periods, the Leeds Sleep Evaluation Questionnaire at the end of each intervention period, and visual ratings at the end of each intervention period (a practice rating at the end of habituation was not analyzed). A screening visit (V1) and a 1-week sleep diary preceded day 1 and defined each participant’s habitual bedtime. (b) Melatonin sampling evening. The assigned lenses were worn from 4 hours before habitual bedtime (T0). Saliva samples were collected 3 hours, 2 hours, 1 hour and 30 minutes before bedtime and at bedtime (T1-T5). In all conditions, a dark-orange overlay was worn over the assigned lenses from T0 to T1. Alt text: Two-panel schematic. Panel a shows a horizontal timeline of six blocks (habituation, Period 1, washout, Period 2, washout, Period 3), with rows below marking when actigraphy, saliva sampling, study visits, sleepiness ratings, the sleep questionnaire and visual ratings took place. Panel b shows the melatonin sampling evening, from 4 hours before bedtime to bedtime, with five saliva samples and the interval during which a dark-orange overlay was worn.

### Ethics

The protocol was approved by the Comité de Protection des Personnes Sud-Méditerranée II (Hôpital Sainte-Marguerite, Marseille, France) in July 2017 and authorized by the French National Agency for Medicines and Health Products Safety (ANSM; ID-RCB 2017-A00079-44) on July 4, 2017. Data processing complied with the reference methodology MR-001 of the French data protection authority (CNIL). The study was conducted in accordance with the Declaration of Helsinki. All participants gave written informed consent, and data were analyzed anonymously.

### Participants

Healthy young adults were recruited from the volunteer database of the Centre du Sommeil et de la Vigilance. Inclusion criteria were age 18 to 50 years; regular bedtimes; habitual use of screen-based electronic devices for at least 2 hours before bedtime; visual acuity of at least 8/10 without spectacles (uncorrected or with contact lenses); normal color vision (Ishihara test); an evening or intermediate chronotype (Morningness-Eveningness Questionnaire score ≤ 58 [33]); and absence of major medical, neurological, psychiatric or ocular disorders. Exclusion criteria were pregnancy or breastfeeding; being a young parent; current use of melatonin or of medications known to affect sleep or circadian rhythms (e.g., antidepressants, hypnotics, beta-blockers); clinically significant insomnia (Insomnia Severity Index > 14 [34]); excessive daytime sleepiness (Epworth Sleepiness Scale > 10 [35]); high risk of obstructive sleep apnea (Berlin Questionnaire [36]); other diagnosed sleep disorders (screened with the HD42 sleep questionnaire of the Centre du Sommeil et de la Vigilance); regular daytime napping; night shift work; transmeridian travel within 1 week before or during the study; a holiday period during the study; and an exclusion period from another study. Standard regulatory criteria also applied (ability to give informed consent, good understanding of French and affiliation to the French social security system). Eligibility was assessed at a screening visit (V1) that included a structured clinical interview on habitual sleep-wake patterns. Participants then kept a sleep diary for 1 week; diary data and the interview were used to define each participant’s habitual bedtime, which served as the reference for all evening procedures.

### Optical conditions

Three lens types were evaluated: (1) clear lenses transmitting the visible spectrum without spectral modification (placebo); (2) dual band-stop lenses attenuating light on average by 55% between 470 and 500 nm and by 44% between 570 and 600 nm, targeting the peak sensitivity of melanopsin (∼480 nm) and the longer-wavelength range proposed for melanopsin bistability (∼590 nm), with a melanopic transmittance of 60% and a luminous transmittance of 70%; and (3) broadband dark-orange lenses blocking virtually all (>99%) blue and green light below 530 nm (ML530 filter; transmittance < 1% up to 534 nm and 50% at 554 nm; positive control). Spectral transmission was measured with a calibrated UV-visible spectrophotometer (LAMBDA 650S, PerkinElmer, USA). Optical metrics were computed from the measured transmittance curves T(λ) between 380 and 780 nm at 1-nm intervals and are reported in the Results. Band attenuation was 100 minus the arithmetic mean of T(λ) over 470-500 nm and over 570-600 nm. Luminous transmittance (Tv) was computed as ΣT(λ)S(λ)V(λ)/ΣS(λ)V(λ), where S(λ) is the relative spectral power distribution of CIE standard illuminant D65 and V(λ) the CIE photopic luminous efficiency function (ISO 13666:2019 [37]). Melanopic transmittance was computed in the same way, with V(λ) replaced by the melanopic action spectrum s_mel(λ) of CIE S 026/E:2018 [38,39]. CIELAB coordinates (a*, b*) of transmitted light were computed according to CIE 15:2018 [40] for illuminant D65 and the CIE 1931 2° standard observer, with the perfect transmitter as reference white.

### Procedures

During habituation (days 1-6), participants were familiarized with actigraphy, questionnaires and saliva sampling, and diary-based bedtimes were confirmed. At an equipment visit (V2), eyewear was fitted and standardized instructions were given on evening light exposure, device use, sleep schedule and caffeine intake. Period 1 ran from day 7 to day 13, Period 2 from day 21 to day 27 and Period 3 from day 35 to day 41, with washouts from day 14 to day 20 and from day 28 to day 34. Throughout the study, participants were instructed to be at home during the 4 hours before habitual bedtime and to use self-luminous devices (computers, tablets, backlit e-readers, televisions or smartphones) during the last 3 hours before bedtime, with screens set to maximum brightness to standardize exposure across participants and periods. On each intervention evening, they wore the assigned lenses during these 4 hours under their usual domestic lighting. Evening luminance in the visual field was documented with Photolux, a high-dynamic-range luminance-mapping application developed at ENTPE (Vaulx-en-Velin, France), installed on each participant’s smartphone; images were taken in the main room during screen use. At the first visit, each participant’s smartphone was cross-calibrated against a common reference smartphone running Photolux by measuring the same reference scene. Because smartphone-based luminance measurements have limited absolute accuracy, they were used only to check that lighting conditions remained comparable across days and periods, and were not included in the analyses. Sleep-wake schedules were kept within ±30 minutes of each participant’s target, as verified by actigraphy. Caffeine intake was restricted in the afternoon and evening and avoided on saliva sampling days. Follow-up visits (V3-V5) took place on the Friday after each sampling evening to collect saliva samples, check actigraphy data and provide the next lenses.

### Actigraphy (primary outcome)

Participants wore a wrist actigraph (MotionWatch 8, CamNtech, Cambridge, UK) on the non-dominant wrist from day 1 to day 41, except during water immersion, and pressed the event marker at lights-off and at final awakening. Data were sampled at 32 Hz, analyzed in 1-minute epochs and scored with the MotionWare sleep-wake algorithm validated against polysomnography [41], in line with practice parameters for actigraphy [42,43]. The primary outcome was L5 onset, the start of the least active 5 consecutive hours of the 24-hour cycle, derived by non-parametric rhythm analysis over the first 5 days of each period. To remove between-participant differences in habitual sleep schedule, L5 onset was expressed relative to each participant’s habitual bedtime, defined before the intervention from the baseline sleep diary and clinical interview, and is reported on a common clock scale with habitual bedtime set at 00:00. Because the same individual reference was used in all three conditions, this re-referencing does not alter within-participant differences between conditions, on which all comparisons were based. L5 onset is a non-parametric marker of rest-activity timing that is associated with chronotype and with other markers of circadian timing [44,45]. Total sleep time was a secondary outcome and was averaged over the same first 5 nights of each period. Sleep onset latency, sleep efficiency and mood (Profile of Mood States) were also recorded as secondary outcomes and are not reported here, to focus on outcomes most directly related to sleep timing, sleep duration and melatonin. Periods with at least 5 valid nights were analyzed.

### Salivary melatonin

Saliva was sampled on one Thursday evening in each period (days 11, 25 and 39) at T1 (3 hours before habitual bedtime), T2 (2 hours), T3 (1 hour), T4 (30 minutes) and T5 (habitual bedtime). A practice sample collected on day 4, during habituation, was not analyzed. Participants wore the assigned lenses from 4 hours before bedtime; during the first hour, a dark-orange overlay was worn over the assigned lenses in all conditions to limit acute light-induced suppression before the first sample, so that T1 provided a common baseline [18,46]. Samples were self-collected at home with standardized devices (Bühlmann, Switzerland), refrigerated, returned the next morning and stored at -20 °C until batch analysis. Melatonin was measured in duplicate by direct double-antibody radioimmunoassay (Direct Saliva Melatonin RIA, RK-DSM2, Bühlmann Laboratories, Switzerland; Synlab, Germany), with a sensitivity of 0.9 pg/mL as stated by the manufacturer. Values at this limit were retained as reported.

Assays were performed by laboratory staff blind to optical condition and sequence. The summary outcomes were the concentration at habitual bedtime (T5) and the area under the concentration-time curve from T1 to T5 (AUC, trapezoidal rule).

### Subjective outcomes

Sleepiness was rated daily with the Karolinska Sleepiness Scale [47] at times scheduled relative to each participant’s habitual bedtime: every 2 hours from 13 to 3 hours before bedtime, then 2 hours, 1 hour and 30 minutes before bedtime and at bedtime. For display, ratings are plotted on a common clock scale with bedtime set at 23:00. At the end of each period, participants completed the Leeds Sleep Evaluation Questionnaire (LSEQ [48]), rating 10 items relative to the habituation week on a 0-10 scale (5 = no change). Items were summed into four domains: getting to sleep (3 items, range 0-30), quality of sleep (2 items, 0-20), awake following sleep (2 items, 0-20) and behaviour following wakening (3 items, 0-30), and into a total score (0-100). Analyses used domain and total sums; for display in Figure 6, scores are shown as mean item scores (sum divided by the number of items, 0-10). Visual experience was assessed at the end of each period with a study-specific questionnaire of four items rated from 0 to 10, higher scores indicating a more favorable rating: visual comfort, color perception, reduction of glare from screens and ambient lighting, and self-perceived aesthetics of the lenses when worn (0 = very poor, 10 = excellent). A practice rating at the end of habituation was not analyzed.

### Sample size

The sample size was calculated a priori for a repeated-measures comparison of L5 onset across the three conditions (two-sided α = 0.05; power = 0.90). As no published estimate of the effect of spectral filtering on actigraphy-derived rest-activity timing was available, a conservative small-to-medium effect size was assumed (Cohen’s f = 0.23), smaller than the within-participant effects of short-wavelength filtering on melatonin reported in earlier crossover studies under laboratory-controlled conditions [49,50], to allow for the greater variability expected under naturalistic domestic conditions. With a within-participant correlation of 0.50, this required 42 participants; 56 were randomized to allow for attrition. With 56 participants, the randomized comparison of dual band-stop with clear lenses had 90% power to detect a standardized within-participant difference (dz) of 0.44 (two-sided α = 0.05). Studies and meta-analyses published after the trial began have since confirmed that the effects of short-wavelength filtering on actigraphic sleep outcomes are small and inconsistent [31,51,52].

### Randomization and masking

Randomization was performed after the inclusion visit (V1), once eligibility had been verified and written informed consent obtained. As soon as the inclusion of a participant had been notified to the sponsor, the AB/BA sequence was assigned according to a computer-generated simple randomization procedure (no blocking) prepared by the study methodologist before the first inclusion, so that investigators could not foresee the next allocation. Twenty-seven participants were allocated to sequence AB (clear lenses first) and 29 to sequence BA. The trial was single-blind: participants were blinded to lens allocation, although the tint of the lenses, particularly of the dark-orange lenses, could not be fully masked. Actigraphy and melatonin data were analyzed with the clear and dual band-stop conditions coded A and B, without knowledge of which code corresponded to which lens.

### Statistical analysis

Data are reported as mean ± SD, with medians for skewed variables; figures show means with 95% confidence intervals (CIs). Unless otherwise stated, outcomes were analyzed with linear mixed-effects models including condition, period (Period 2 vs. Period 1) and sequence (AB vs. BA) as fixed effects and a random intercept for participant, estimated by restricted maximum likelihood. Because dark-orange lenses were always worn in Period 3, their effect could not be separated from a Period 3 effect. The overall effect of condition was tested by likelihood-ratio test, and pairwise contrasts were estimated with 95% CIs. The randomized comparison of dual band-stop with clear lenses was the primary comparison; comparisons with dark-orange lenses were secondary. P-values for the three pairwise contrasts were adjusted with the Holm-Bonferroni procedure; for the LSEQ, adjustment was applied across the four domains, and the total score was not adjusted. Karolinska Sleepiness Scale ratings were analyzed by repeated-measures analysis of variance with condition and time of day as within-subject factors, and visual ratings by repeated-measures analysis of variance with condition as within-subject factor, followed by Bonferroni-adjusted pairwise comparisons.

Melatonin concentrations were right-skewed; bedtime concentration and AUC were therefore log-transformed, and effects are reported as geometric mean ratios with 95% CIs, together with mean differences in pg/mL from models on the original scale. The time course was analyzed with a mixed model on log concentration including condition, time (T1-T5) and their interaction, with random intercepts for participant and for participant-by-condition; contrasts at T2-T5 were Holm-adjusted across time points. In exploratory analyses, the time at which melatonin first reached 3 pg/mL was estimated by linear interpolation, and melatonin relative to dark-orange lenses was expressed as 1 - 1/ratio.

Sensitivity analyses comprised Wilcoxon signed-rank tests (Holm-adjusted) and Friedman tests; for actigraphy, paired t-tests and models with participant as a fixed effect; for melatonin, substitution of values at the assay sensitivity limit (0.9 pg/mL) by half that value (0.45 pg/mL) and normalization of bedtime concentration to T1. Mixed models used all available observations, assuming data missing at random, without imputation. All tests were two-sided with α = 0.05. Analyses were performed in Python 3.13 (statsmodels 0.15, SciPy 1.18) and Statistica 13.5 (Karolinska Sleepiness Scale and visual ratings).

## Results

### Participants

Of 61 young adults assessed for eligibility, 5 were excluded (morning chronotype with a Morningness-Eveningness Questionnaire score > 58, n = 4; declined to participate, n = 1), and 56 were randomized: 27 to sequence AB (clear lenses first) and 29 to sequence BA (Figure 2). The sample comprised 30 women and 26 men with a mean age of 27.9 ± 5.8 years (range 20-40); characteristics by sequence are shown in Table 1. All participants received the allocated lenses in each of the three periods, none discontinued or was lost to follow-up, and all provided at least 5 valid actigraphy nights per period, so that actigraphy and LSEQ analyses included all 56 participants. Visual ratings with dark-orange lenses were missing for 4 participants (n = 52 for that condition). Six participants (three in each sequence) were excluded from melatonin analyses because of insufficient saliva volume, leaving 50 (24 in sequence AB and 26 in sequence BA). The first participant was enrolled on August 24, 2017, and the last participant completed the study on October 27, 2017, before the end of daylight saving time. No adverse events were reported. Averaged over all measurements, evening luminance in the visual field was approximately 90 ± 35 Cd/m² (mean ± SD) and remained in a similar range across periods.

**Figure 2.**
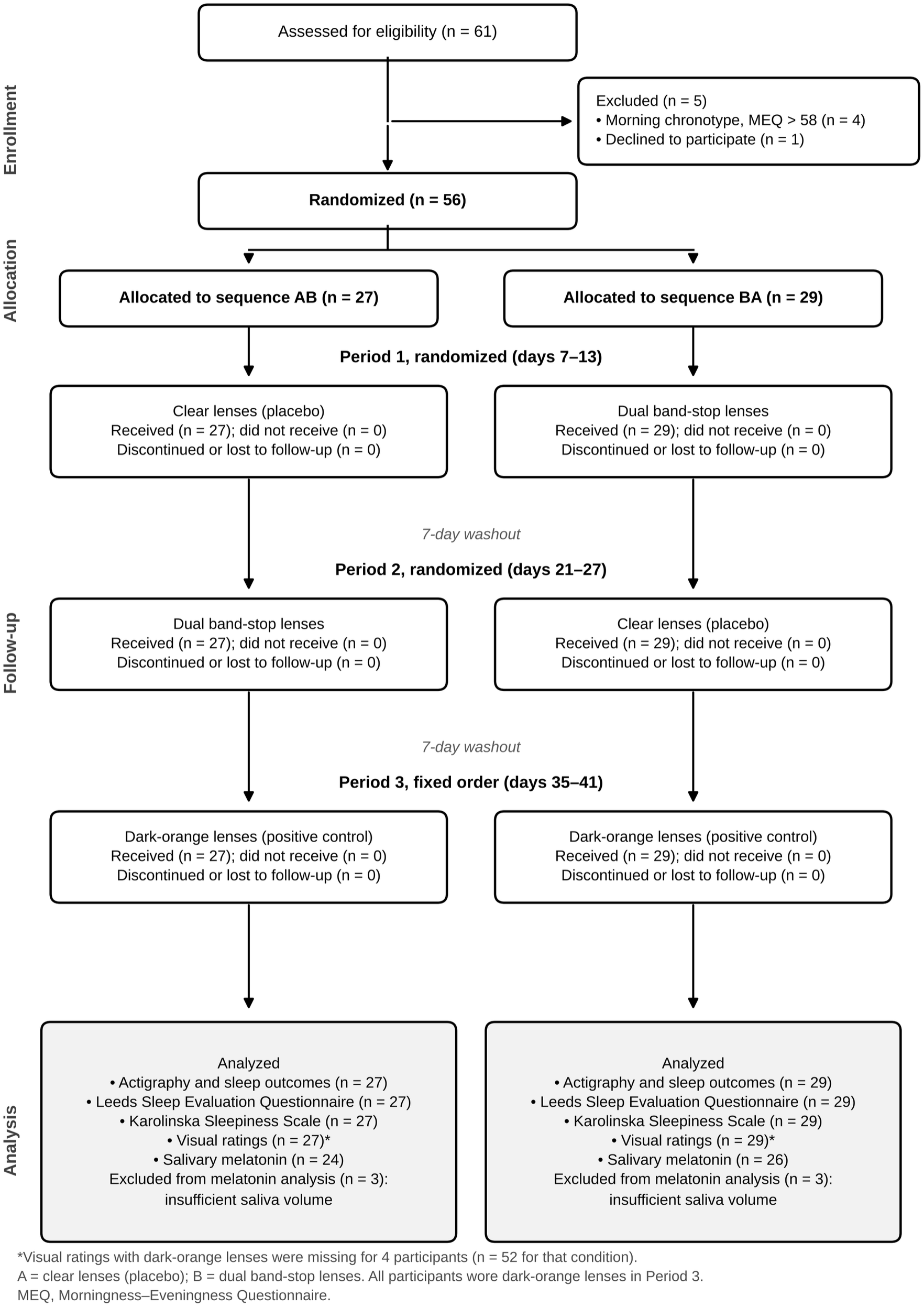
CONSORT flow diagram of participants through enrollment, allocation, the three intervention periods and analysis. A, clear lenses (placebo); B, dual band-stop lenses. All participants wore dark-orange lenses (positive control) in Period 3. Visual ratings with dark-orange lenses were missing for 4 participants (n = 52 for that condition), and 6 participants (3 in each sequence) were excluded from melatonin analyses because of insufficient saliva volume. MEQ, Morningness-Eveningness Questionnaire. Alt text: Flow diagram. Of 61 people assessed, 5 were excluded (4 with a morning chronotype, 1 declined) and 56 were randomized to sequence AB (27) or BA (29). In both sequences all participants received each of the three lens conditions and none was lost to follow-up; all were analyzed for actigraphy and questionnaires, and 24 and 26 participants, respectively, for melatonin.

**Table 1.**
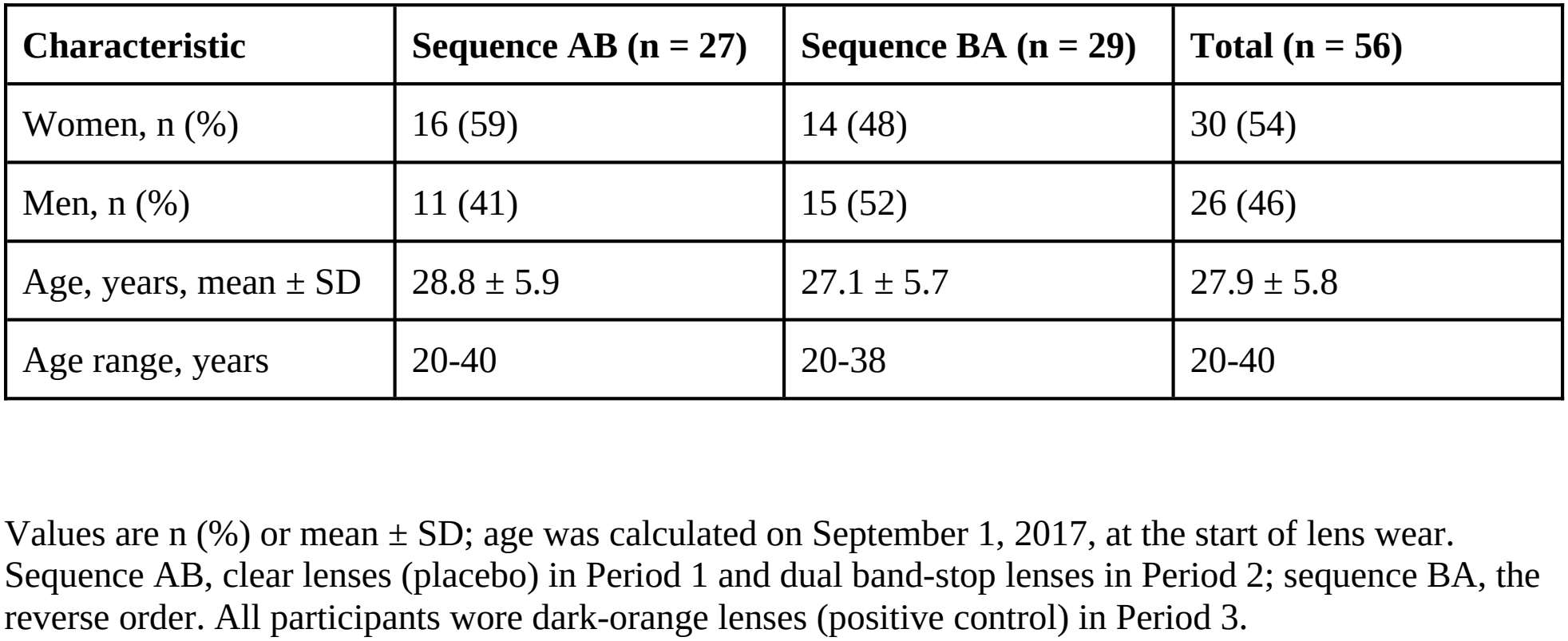
Characteristics of participants by randomization sequence.

| **Characteristic** | **Sequence AB (n = 27)** | **Sequence BA (n = 29)** | **Total (n = 56)** |
|---|---|---|---|
| Women, n (%) | 16 (59) | 14 (48) | 30 (54) |
| Men, n (%) | 11 (41) | 15 (52) | 26 (46) |
| Age, years, mean ± SD | 28.8 ± 5.9 | 27.1 ± 5.7 | 27.9 ± 5.8 |
| Age range, years | 20-40 | 20-38 | 20-40 |

Values are n (%) or mean ± SD; age was calculated on September 1, 2017, at the start of lens wear. Sequence AB, clear lenses (placebo) in Period 1 and dual band-stop lenses in Period 2; sequence BA, the reverse order. All participants wore dark-orange lenses (positive control) in Period 3.

### Optical characteristics

Optical characteristics are summarized in Table 2, and spectral transmittance curves are shown in Figure 3. Dual band-stop lenses attenuated light by 55% between 470 and 500 nm and by 44% between 570 and 600 nm, reducing melanopic transmittance to 60% while maintaining a luminous transmittance of 70% and a small color shift (a* = 8, b* = 1). Clear lenses attenuated less than 5% of light in both bands, with near-complete melanopic (96%) and luminous (98%) transmittance and no noticeable color shift (a* = 0, b* = 2). Dark-orange lenses blocked virtually all light (>99%) between 470 and 500 nm, reducing melanopic transmittance to 3%, but also reduced luminous transmittance to 46% and produced a marked color shift (a* = 42, b* = 125).

**Figure 3.**
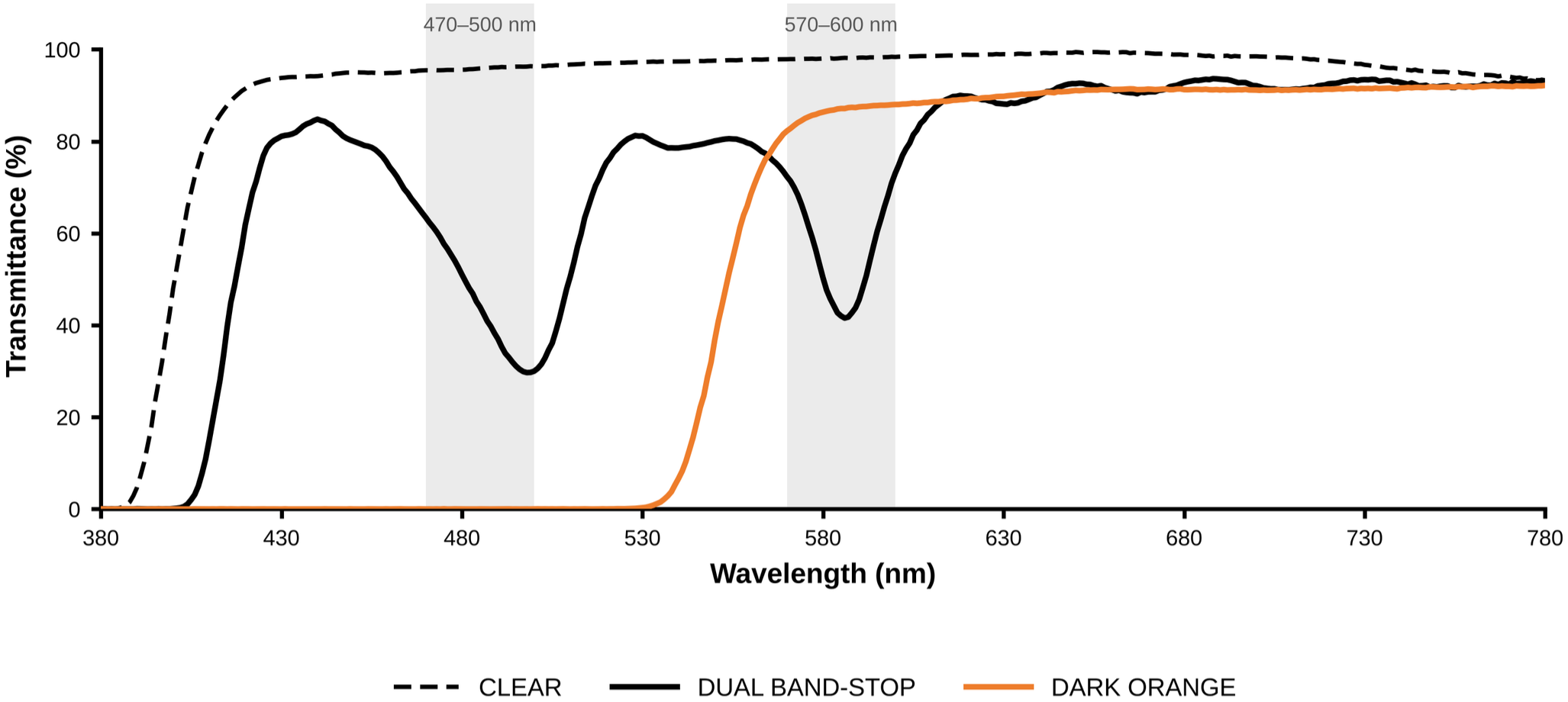
Spectral transmittance of the three lenses across the visible spectrum (380-780 nm): clear lenses (placebo), dual band-stop lenses and dark-orange lenses (positive control). Grey bands mark the two attenuation bands reported in Table 2 (470-500 and 570-600 nm). Alt text: Line graph of transmittance against wavelength from 380 to 780 nm for three lenses. The clear lens transmits nearly all visible light. The dual band-stop lens shows two dips, near 498 and 586 nm, within shaded bands at 470-500 and 570-600 nm. The dark-orange lens transmits almost no light below about 530 nm and rises steeply above it.

**Table 2.** Spectral properties of the lenses.

| **Property** | **Dual band-stop lenses (test)** | **Clear lenses (placebo)** | **Dark-orange lenses (positive control)** |
|---|---|---|---|
| Mean transmittance 470-500 nm, % (attenuation) | 45 (55) | 96 (4) | <1 (>99) |
| Mean transmittance 570-600 nm, % (attenuation) | 56 (44) | 98 (2) | 86 (14) |
| Melanopic transmittance, D65 (%) | 60 | 96 | 3 |
| Luminous transmittance, Tv, D65 (%) | 70 | 98 | 46 |
| CIELAB a* | 8 | 0 | 42 |
| CIELAB b* | 1 | 2 | 125 |

Values computed from the measured spectral transmittance curves (Figure 3; 380-780 nm, 1-nm steps). Band transmittance, mean transmittance over the stated wavelength range, with attenuation (100 minus mean transmittance) in parentheses; dark-orange lenses transmitted less than 1% of light up to 534 nm. Melanopic transmittance, transmittance weighted by the CIE S 026 melanopic action spectrum for CIE standard illuminant D65. Tv, luminous transmittance for illuminant D65 and the CIE photopic luminous efficiency function. a\*, b\*, CIELAB coordinates of transmitted light for illuminant D65 and the CIE 1931 2° standard observer (positive a\* indicates a red-magenta shift, positive b\* a yellow shift). Spectral transmission was measured with a calibrated UV-visible spectrophotometer (LAMBDA 650S, PerkinElmer).

### L5 onset (primary outcome)

In the primary, randomized comparison, L5 onset occurred 25 minutes earlier with dual band-stop than with clear lenses (95% CI 22 to 28; adjusted p < .001; n = 56) (Figure 4b). Expressed relative to habitual bedtime, mean ± SD L5 onset occurred 1 h 29 min ± 16 min after bedtime with clear lenses and 1 h 04 min ± 8 min with dual band-stop lenses. The advance was observed in every participant (median within-participant difference -23 minutes, interquartile range -29 to -20; standardized effect d_z = 2.0) and in both randomization sequences (-28 minutes in sequence AB and -23 minutes in sequence BA). It was unchanged in sensitivity analyses using a paired t-test, a Wilcoxon signed-rank test or a model with participant as a fixed effect (all p < .001).

**Figure 4.**
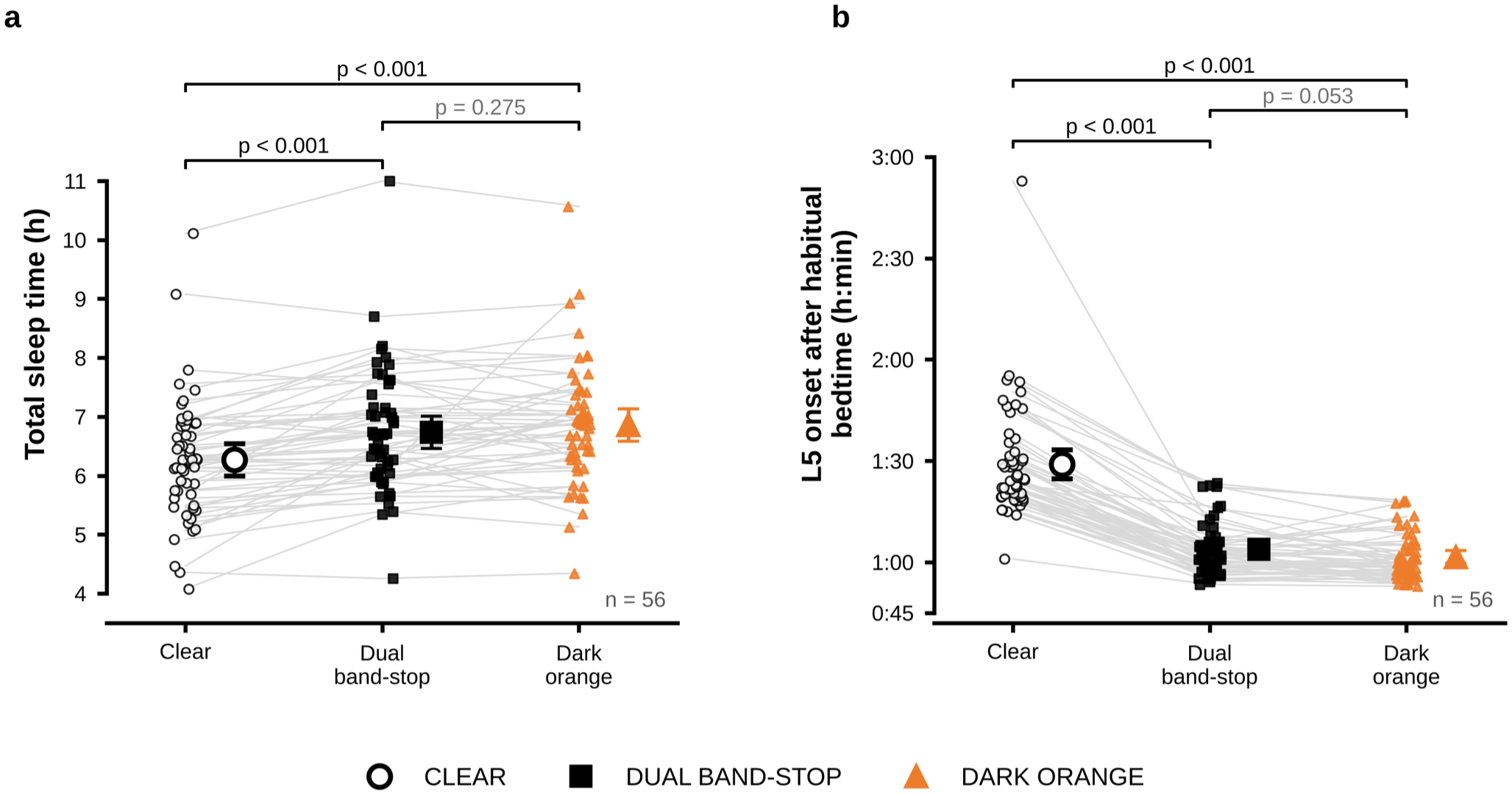
Actigraphic outcomes by optical condition (n = 56). (a) Total sleep time and (b) L5 onset (start of the least active 5 consecutive hours), expressed as time after each participant’s habitual bedtime, averaged over the first 5 days of each period with clear (placebo), dual band-stop and dark-orange (positive control) lenses. Small symbols show individual values, with grey lines joining the three conditions of each participant; large symbols show means, and error bars 95% confidence intervals. P-values are from linear mixed models adjusted for period and sequence, Holm-adjusted across the three pairwise comparisons. Alt text: Two dot plots showing individual participant values joined by lines across the three conditions, with means and 95% confidence intervals. In panel a, total sleep time is shorter with clear lenses than with dual band-stop or dark-orange lenses. In panel b, L5 onset after habitual bedtime is earlier with dual band-stop and dark-orange lenses than with clear lenses. P-values are shown above brackets.

Across the three conditions, the effect of condition was significant (likelihood-ratio χ²(2) = 166.0, p < .001). With dark-orange lenses, L5 onset occurred 1 h 02 min ± 7 min after bedtime, 29 minutes earlier than with clear lenses (95% CI 25 to 32; adjusted p < .001). L5 onset was 3.4 minutes later with dual band-stop than with dark-orange lenses (95% CI 0.0 to 6.8; adjusted p = .053; Wilcoxon p = .01); this comparison was not randomized, because dark-orange lenses were always worn in Period 3. No period effect was detected (-2 minutes, 95% CI -6 to 1; p = .12). L5 onset was on average 6 minutes earlier in sequence BA than in sequence AB (p = .01), which may reflect between-participant differences or carryover; the advance with dual band-stop lenses was nevertheless large in both sequences.

### Total sleep time

Total sleep time differed across conditions (likelihood-ratio χ²(2) = 38.6, p < .001). Mean ± SD total sleep time was 6.27 ± 1.03 h with clear lenses, 6.73 ± 1.02 h with dual band-stop lenses and 6.86 ± 1.02 h with dark-orange lenses. Compared with clear lenses, total sleep time was 28 minutes longer with dual band-stop lenses (95% CI 18 to 38; adjusted p < .001), in 48 of 56 participants, and 34 minutes longer with dark-orange lenses (95% CI 23 to 46; adjusted p < .001). Total sleep time did not differ between dual band-stop and dark-orange lenses (-6 minutes, 95% CI -17 to 5; adjusted p = .28). No period effect was detected (-2 minutes, 95% CI -12 to 8; p = .67), and Wilcoxon signed-rank tests gave the same conclusions (Figure 4a).

### Salivary melatonin

Melatonin data were available for 50 participants; six were excluded because of insufficient saliva volume for assay. At T1, measured under a common dark-orange overlay, concentrations did not differ between conditions (GMR dual band-stop/clear 1.05, 95% CI 0.85-1.28; p = .67). Thereafter, melatonin rose faster with both filtering lenses (condition × time χ²(8) = 46.9, p < .001; Figure 5a). At bedtime, concentrations were 7.6 ± 6.6 pg/mL with clear lenses, 13.0 ± 8.5 pg/mL with dual band-stop lenses and 13.0 ± 7.6 pg/mL with dark-orange lenses (condition χ²(2) = 75.6, p < .001; Table 3). Compared with clear lenses, dual band-stop lenses increased bedtime melatonin by 5.4 pg/mL (95% CI 4.2-6.6; GMR 1.90, 95% CI 1.66-2.18; adjusted p < .001) and evening melatonin output (AUC GMR 1.60, 95% CI 1.41-1.83; adjusted p < .001). Bedtime melatonin was higher with dual band-stop than with clear lenses in all 50 participants (Figure 5b).

**Figure 5.**
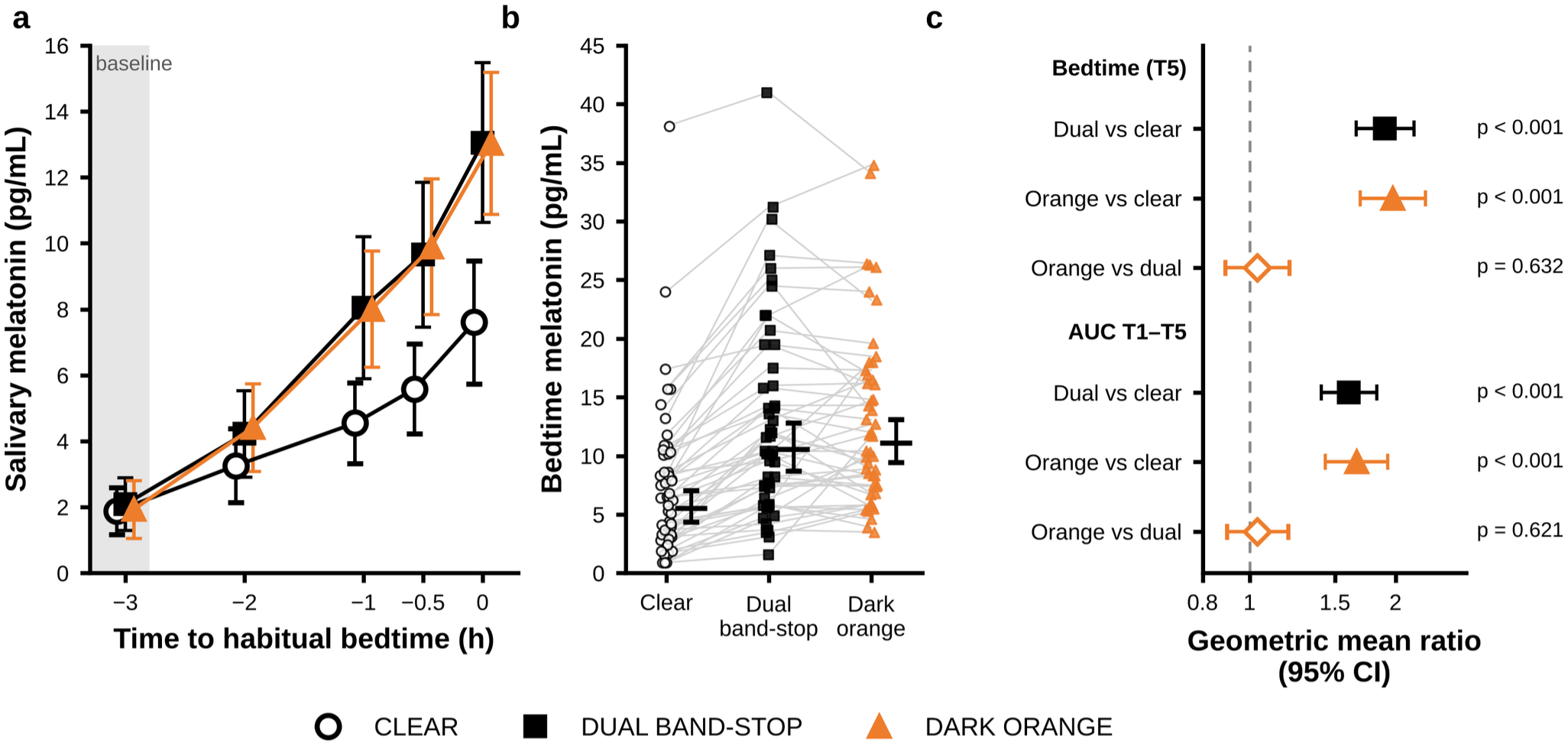
Evening salivary melatonin by optical condition (n = 50). (a) Mean concentration from 3 hours before to habitual bedtime with clear (placebo), dual band-stop and dark-orange (positive control) lenses; error bars, 95% confidence intervals. The shaded area marks the baseline sample (T1), collected while all participants wore a dark-orange overlay. (b) Individual bedtime concentrations (T5); grey lines join values from the same participant; black bars show geometric means with 95% confidence intervals. (c) Geometric mean ratios with 95% confidence intervals for bedtime concentration and area under the curve (T1-T5), from linear mixed models on log-transformed values adjusted for period and sequence; p-values are Holm-adjusted across the three contrasts. Alt text: Three panels. Panel a is a line graph of mean salivary melatonin from 3 hours before bedtime to bedtime for the three conditions, with concentrations rising more with dual band-stop and dark-orange lenses than with clear lenses. Panel b shows individual bedtime concentrations joined across conditions, with geometric means. Panel c is a forest plot of geometric mean ratios with 95% confidence intervals for bedtime concentration and area under the curve.

**Table 3.**
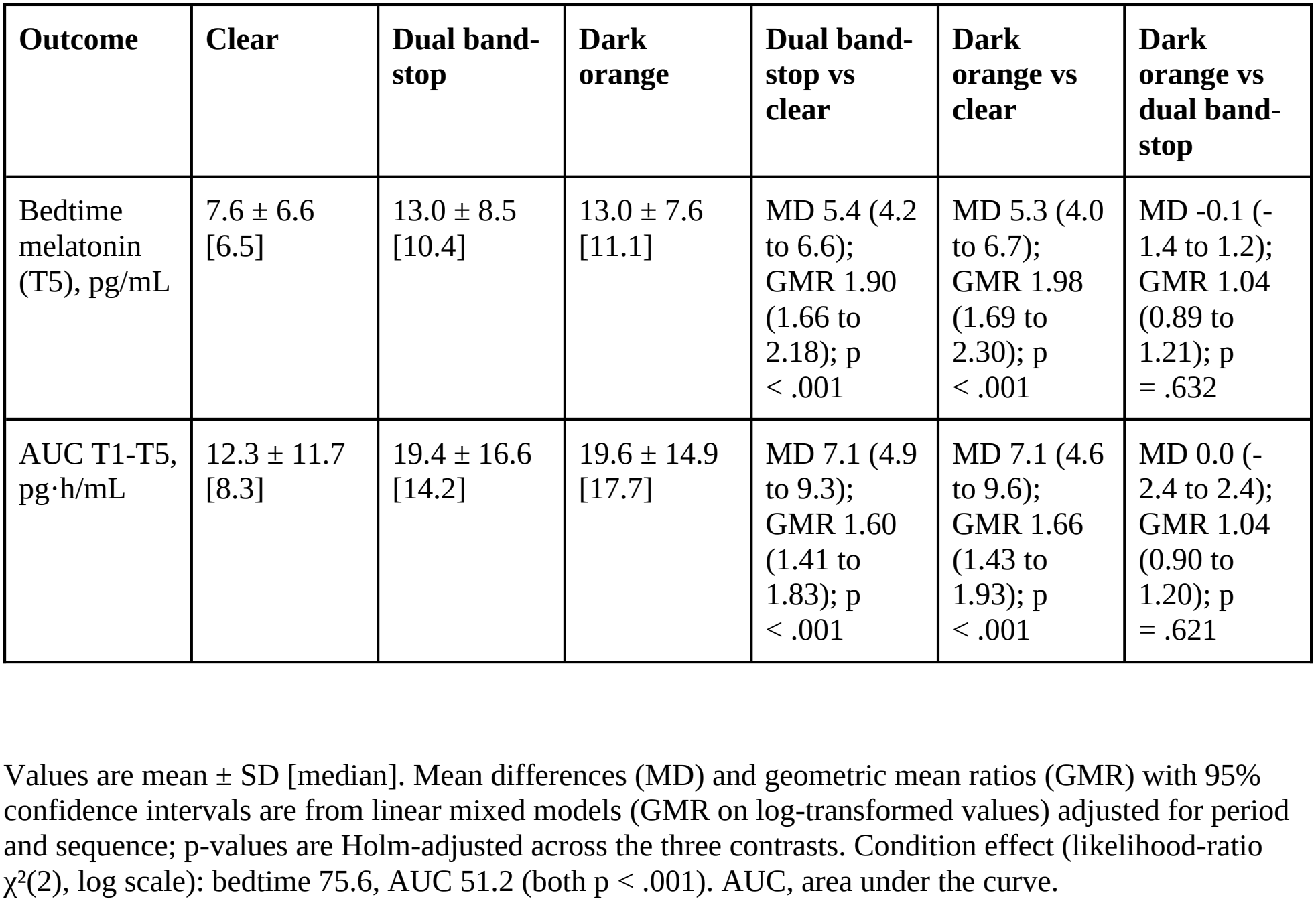
Evening salivary melatonin by optical condition (n = 50)

The difference from clear lenses was already present 2 hours before bedtime (GMR 1.25, 95% CI 1.02-1.54; adjusted p = .028) and increased to 1.70, 1.86 and 1.90 at 1 hour, 30 minutes and bedtime (all adjusted p < .001). Dual band-stop and dark-orange lenses did not differ at any time point (all adjusted p = 1.00), nor for bedtime concentration (GMR dark-orange/dual band-stop 1.04, 95% CI 0.89-1.21; adjusted p = .63) or AUC (1.04, 95% CI 0.90-1.20; adjusted p = .62; Figure 5c). By bedtime, the 3 pg/mL threshold had not been reached by 11 of 50 participants with clear lenses, 1 with dual band-stop lenses and none with dark-orange lenses; the threshold was reached a median of 19 minutes earlier with dual band-stop than with clear lenses (p < .001). Relative to dark-orange lenses, bedtime melatonin was 49% (95% CI 41-57%) lower with clear lenses and 4% (95% CI -12 to 17%) lower with dual band-stop lenses; dual band-stop lenses thus recovered more than 90% of the melatonin deficit observed with clear lenses. No period (p = .65) or sequence (p = .58) effects were detected. All sensitivity analyses gave consistent results (Supplementary Table S1 and Supplementary Figure S1).

### Subjective sleep

LSEQ scores differed by condition in all four domains (likelihood-ratio χ²(2) = 6.5-26.9, all p ≤ .038) and for the total score (χ²(2) = 25.0, p < .001; n = 56; Table 4, Figure 6). Compared with clear lenses, dual band-stop lenses improved quality of sleep (11.8 ± 2.4 vs. 10.3 ± 3.2; difference 1.5, 95% CI 0.7-2.4; adjusted p = .002), behaviour following wakening (17.1 ± 4.0 vs. 15.2 ± 4.6; difference 1.9, 95% CI 0.4-3.4; adjusted p = .038) and the total score (57.4 ± 10.2 vs. 52.3 ± 14.2; difference 5.3, 95% CI 1.6-8.9; p = .004), whereas getting to sleep and awake following sleep did not differ significantly (adjusted p ≥ .17). Differences between dual band-stop and clear lenses, expressed per item, are shown in Figure 6b.

**Figure 6.**
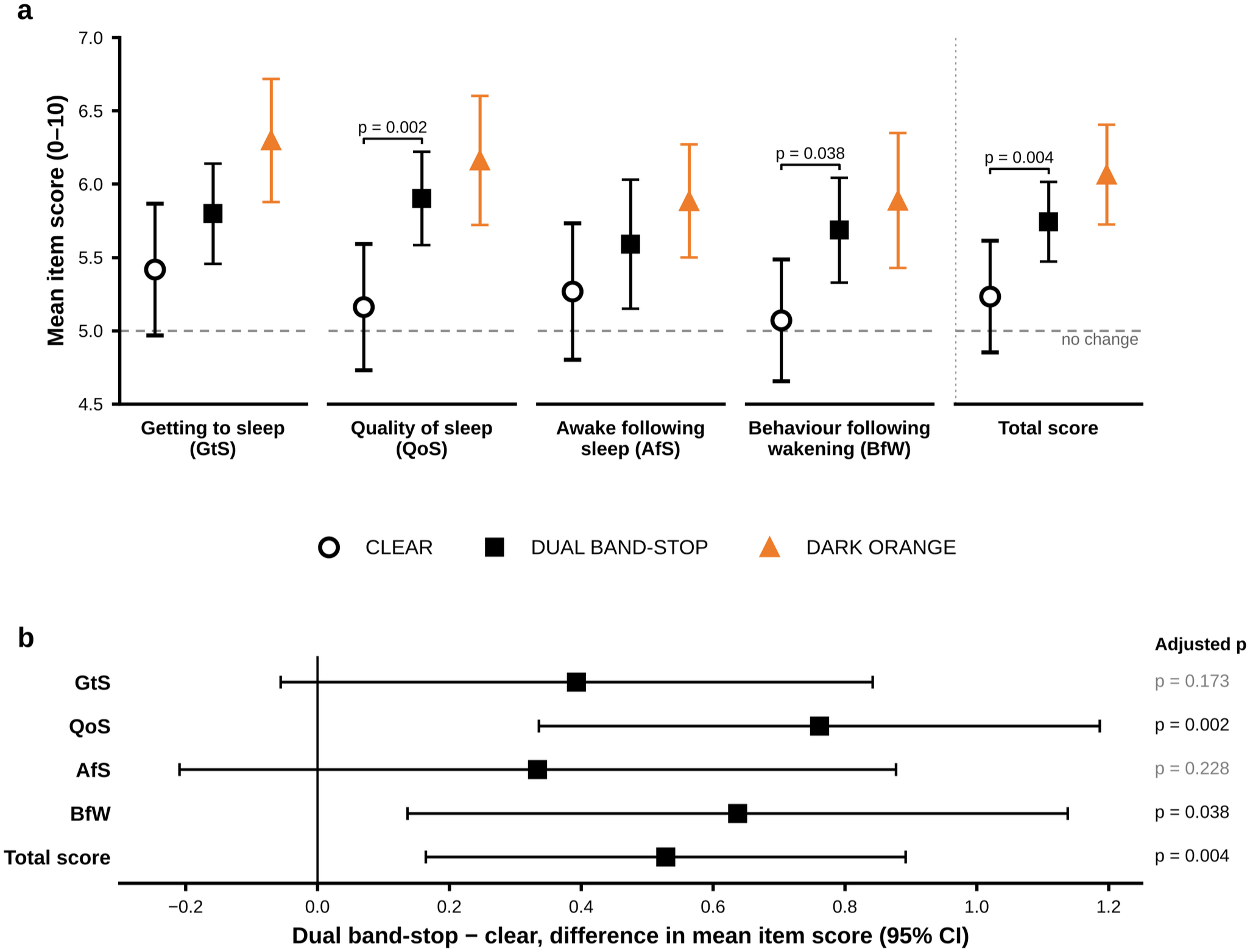
Subjective sleep by optical condition (n = 56). (a) Leeds Sleep Evaluation Questionnaire domains and total score after each 7-day period with clear (placebo), dual band-stop and dark-orange (positive control) lenses, shown as the mean item score (0-10; 5 = no change from the habituation week, dashed line). Symbols show means; error bars, 95% confidence intervals; brackets show significant dual band-stop versus clear contrasts. (b) Differences between dual band-stop and clear lenses estimated by linear mixed models adjusted for period and sequence, expressed per item, with 95% confidence intervals; adjusted p-values are shown on the right (Holm correction across the four domains; total score unadjusted). Dark-orange lenses, always worn in Period 3, are shown descriptively; their contrasts are reported in Table 4. GtS, getting to sleep; QoS, quality of sleep; AfS, awake following sleep; BfW, behaviour following wakening. Domain sums are reported in Table 4. Alt text: Two panels. Panel a shows mean item scores with 95% confidence intervals for the four Leeds Sleep Evaluation Questionnaire domains and the total score under the three conditions, with a dashed reference line at 5 (no change); brackets mark significant differences between dual band-stop and clear lenses. Panel b is a forest plot of differences between dual band-stop and clear lenses with 95% confidence intervals and adjusted p-values.

**Table 4.** Leeds Sleep Evaluation Questionnaire domain scores by optical condition (n = 56)

| **LSEQ domain** | **Clear** | **Dual band-stop** | **Dark orange** | **Dual band-stop - clear (95% CI)** | **Adj. p** | **Dark orange - clear (95% CI)** | **Adj. p** | **Dark orange - dual band-stop (95% CI)** | **Adj. p** |
|---|---|---|---|---|---|---|---|---|---|
| Getting to sleep (GtS, /30) | 16.2 ± 5.0 | 17.4 ± 3.8 | 18.9 ± 4.7 | 1.2 (-0.2 to 2.5) | .173 | 3.2 (1.6 to 4.7) | <.001 | 2.0 (0.5 to 3.5) | .037 |
| Quality of sleep (QoS, /20) | 10.3 ± 3.2 | 11.8 ± 2.4 | 12.3 ± 3.3 | 1.5 (0.7 to 2.4) | .002 | 2.6 (1.6 to 3.5) | <.001 | 1.1 (0.1 to 2.0) | .079 |
| Awake following sleep (AfS, /20) | 10.5 ± 3.5 | 11.2 ± 3.3 | 11.8 ± 2.9 | 0.7 (-0.4 to 1.8) | .228 | 1.6 (0.4 to 2.8) | .011 | 0.9 (-0.3 to 2.1) | .131 |
| Behaviour following wakening (BfW, /30) | 15.2 ± 4.6 | 17.1 ± 4.0 | 17.7 ± 5.2 | 1.9 (0.4 to 3.4) | .038 | 3.5 (1.8 to 5.2) | <.001 | 1.6 (-0.1 to 3.3) | .121 |
| Total score (/100) | 52.3 ± 14.2 | 57.4 ± 10.2 | 60.6 ± 12.7 | 5.3 (1.6 to 8.9) | .004* | 10.9 (6.8 to 15.0) | <.001* | 5.6 (1.5 to 9.6) | .007* |

Values are mean ± SD. Differences are estimates from linear mixed models adjusted for period and sequence, with 95% confidence intervals; p-values are Holm-adjusted across the four domains. \*Unadjusted. Contrasts involving dark-orange lenses are not randomized: dark-orange lenses were always worn in Period 3, and the model can estimate only the Period 2 - Period 1 effect, so these contrasts include any Period 3 effect and, given the increase in scores across periods, probably overestimate the effect of dark-orange lenses. Condition effect (likelihood-ratio χ<sup>2</sup>(2)): GtS 16.0, QoS 26.9, AfS 6.5, BfW 16.3, total 25.0 (all p ≤ .038). Period effect (Period 2 - Period 1): QoS +1.1 (p = .008), BfW +2.1 (p = .008), total +4.9 (p = .008). Sequence effect: BfW p = .049, other domains p ≥ .14. GtS, getting to sleep; QoS, quality of sleep; AfS, awake following sleep; BfW, behaviour following wakening.

Non-parametric analyses confirmed the improvement in quality of sleep (adjusted p = .003), but not in behaviour following wakening (adjusted p = .084). Relative to the habituation week, no domain changed with clear lenses (all adjusted p ≥ .27), whereas all four improved with dual band-stop lenses (adjusted p ≤ .010). Dark-orange lenses yielded higher scores than clear lenses in all domains (adjusted p ≤ .011) and exceeded dual band-stop lenses for getting to sleep only (difference 2.0, 95% CI 0.5-3.5; adjusted p = .037). These contrasts are not randomized: dark-orange lenses were always worn in Period 3, and LSEQ scores increased from Period 1 to Period 2 (total score +4.9, p = .008), so they probably overestimate the effect of dark-orange lenses.

Ratings were higher in Period 2 than in Period 1 for quality of sleep (+1.1, p = .008), behaviour following wakening (+2.1, p = .008) and the total score (+4.9, p = .008). A sequence effect was observed for behaviour following wakening (p = .049) but not for other domains (all p ≥ .14).

### Subjective sleepiness

Subjective sleepiness, assessed with the Karolinska Sleepiness Scale, increased across the day as expected but did not differ across conditions (all p > .05) (Supplementary Figure S2).

### Visual experience

Visual ratings were available for all 56 participants with clear and dual band-stop lenses and for 52 with dark-orange lenses. All four items differed across conditions (all p < .001) (Figure 7). Visual comfort was similar with dual band-stop and clear lenses (mean 6.8, 95% CI 6.2-7.4, vs. 6.5, 5.7-7.3) and lower with dark-orange lenses (4.1, 3.2-4.9; p < .001 vs. both). Glare reduction was rated higher with dual band-stop (7.4, 6.9-7.9) and dark-orange lenses (7.9, 7.3-8.5) than with clear lenses (5.9, 5.1-6.6; both p < .001), with no difference between the two filtering lenses. Color perception and aesthetics followed a graded pattern: highest with clear lenses (8.5, 8.0-9.1, and 9.4, 8.9-9.9), intermediate with dual band-stop lenses (5.5, 4.8-6.1, and 6.1, 5.3-6.8) and lowest with dark-orange lenses (2.3, 1.6-3.0, and 2.0, 1.4-2.5; all pairwise p < .001). Dual band-stop lenses thus retained the visual comfort of clear lenses and the glare reduction of dark-orange lenses, at the cost of a moderate reduction in color perception and aesthetics relative to clear lenses.

**Figure 7.**
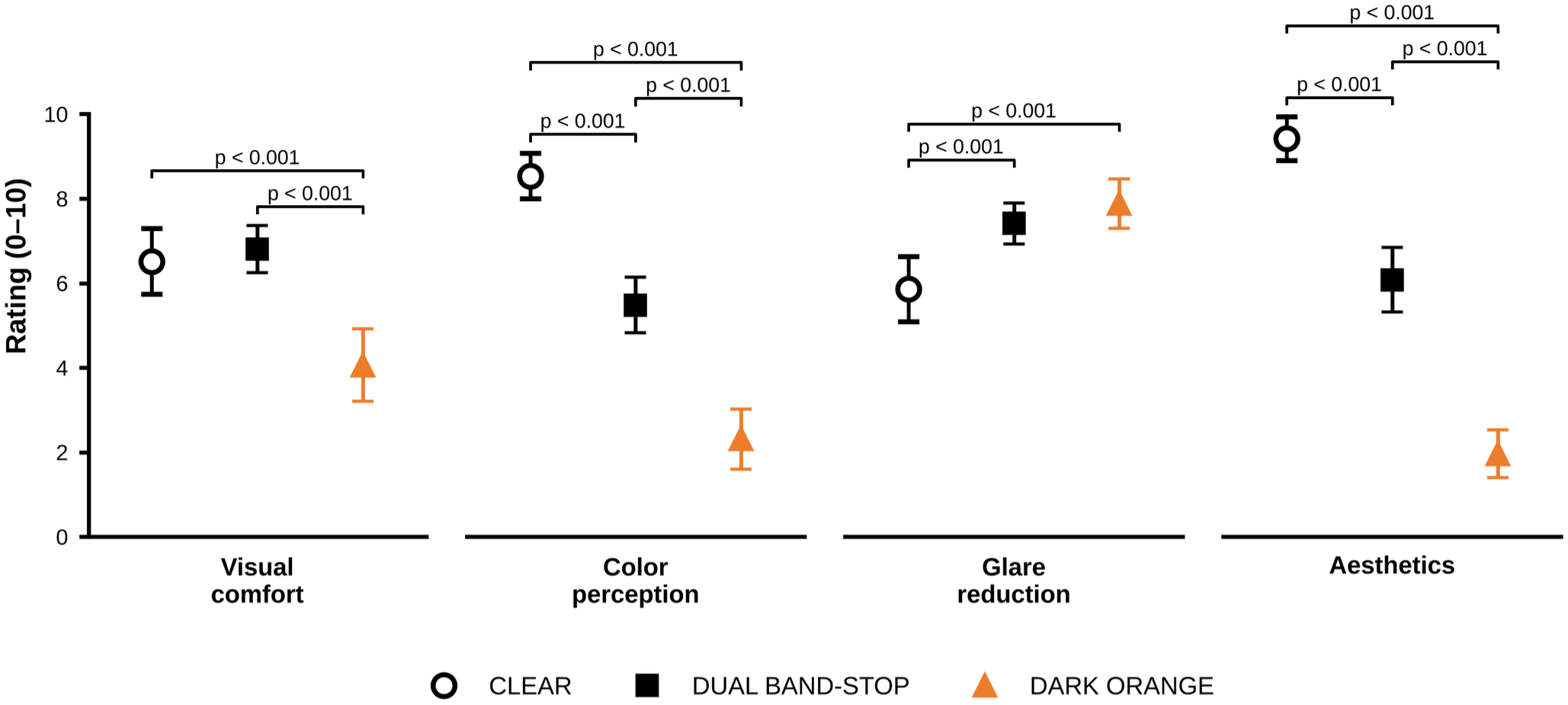
Visual ratings by optical condition. Visual comfort, color perception, glare reduction and aesthetics were rated on 0-10 scales after each period with clear (placebo; n = 56), dual band-stop (n = 56) and dark-orange (positive control; n = 52) lenses. Symbols show means; error bars, 95% confidence intervals. Brackets indicate pairwise comparisons with Bonferroni-adjusted p < .001 (repeated-measures analysis of variance); unmarked pairs did not differ significantly. Alt text: Grouped dot plot of mean ratings from 0 to 10, with 95% confidence intervals, for visual comfort, color perception, glare reduction and aesthetics under the three lens conditions. Brackets mark significant pairwise differences.

## Discussion

This trial tested whether attenuating two melanopsin-relevant spectral bands could protect sleep and circadian physiology from evening light under real-world domestic conditions while preserving near-normal vision. Compared with clear lenses, dual band-stop lenses advanced actigraphic L5 onset by 25 minutes, lengthened total sleep time by 28 minutes, nearly doubled bedtime salivary melatonin and improved perceived sleep quality. Melatonin outcomes did not differ from those obtained with broadband dark-orange lenses, whereas visual comfort, color perception and appearance were rated markedly better. To our knowledge, this is the first trial to show that selective spectral filtering yields melatonin effects similar to those of broadband blocking outside the laboratory.

Melatonin provides the most direct physiological evidence of efficacy. Concentrations were similar across conditions at T1, when all participants wore a dark-orange overlay, and diverged progressively over the last 2 hours before bedtime, reaching a 1.9-fold difference at bedtime. This time course argues against a baseline imbalance and is consistent with cumulative attenuation of melanopsin-driven suppression during evening light exposure. Bedtime melatonin was higher with dual band-stop than with clear lenses in every participant, and 11 participants did not reach 3 pg/mL by bedtime with clear lenses, compared with one with dual band-stop lenses. Relative to dark-orange lenses, melatonin was 49% lower with clear lenses but only 4% lower with dual band-stop lenses, and the 95% CI of the dark-orange/dual band-stop ratio (0.89 to 1.21) indicates that bedtime melatonin was unlikely to be more than about 21% higher with dark-orange lenses, although this comparison was not randomized. Full short-wavelength blocking therefore does not appear necessary to obtain a substantial melatonin benefit in domestic settings.

The actigraphy results extend this effect to sleep outcomes that matter in daily life. L5 onset occurred earlier and total sleep time was 28 minutes longer (95% CI 18 to 38) with dual band-stop lenses. A gain of this size may be meaningful, particularly for an intervention that is limited to the pre-sleep period and imposes no other behavioral constraint. L5 onset is, however, a marker of rest-activity timing and not of endogenous circadian phase; it is not equivalent to dim-light melatonin onset. Our results therefore support earlier rest-phase timing, plausibly mediated by reduced evening circadian light input, rather than a demonstrated phase advance of the circadian clock.

Subjective outcomes were consistent with the objective findings. Perceived quality of sleep improved with dual band-stop lenses, and the total LSEQ score increased. Clear lenses produced no change from the habituation week in any domain, which suggests that non-specific expectancy effects of wearing glasses were limited. Effects on other LSEQ domains were smaller and less robust; in particular, the improvement in behaviour following wakening was not confirmed by non-parametric analysis. Daily sleepiness ratings on the Karolinska Sleepiness Scale did not differ across conditions. Short-term changes in sleep timing and duration may be captured more readily by retrospective sleep-quality judgments than by sleepiness scales in healthy young adults with little daytime impairment.

The visual results are central to the translational value of these findings. Broadband dark-orange lenses reduce melanopic stimulation and improve sleep outcomes [18,30,31], but they transmit less than half of visible light and distort color, which limits sustained use during ordinary evening activities. Device-based night modes act only on screens and leave ambient lighting unchanged [10]. Dual band-stop lenses transmitted 70% of visible light and 60% of melanopically weighted light. They were rated as comfortable as clear lenses and reduced glare as much as dark-orange lenses, possibly reflecting the attenuation of short wavelengths, and although color perception and aesthetics were rated lower than with clear lenses, they were rated markedly better than with dark-orange lenses. The residual color shift (a* = 8) and the spectral notches of the dual band-stop design therefore remain noticeable but appear far better tolerated than broadband blocking. Because the circadian system integrates light from all sources reaching the retina, ocular filtering offers source-independent protection. For long-term use in healthy populations, acceptability may matter as much as physiological efficacy, since an intervention that is worn consistently is more likely to be effective in practice.

These findings also support a broader principle. Circadian responses depend on the spectral composition of light rather than on photopic illuminance alone, and lowering melanopic irradiance while preserving cone-mediated vision can shift melatonin and sleep in the laboratory [20,27]. The present results extend this framework to free-living conditions and suggest that targeting narrow, melanopsin-relevant bands can be sufficient to obtain a substantial physiological effect. The same principle could inform lighting and display design. These similar effects were obtained although the two filters reduced the melanopic dose very differently: dual band-stop lenses transmitted 60% of melanopically weighted light, whereas dark-orange lenses transmitted 3% (Table 2). Two explanations, which are not mutually exclusive, may account for this. First, the melatonin response to evening light follows a non-linear, saturating dose-response relationship, with half-maximal suppression reached at light levels typical of ordinary indoor environments [46,53]. Under domestic lighting, a 40% reduction in melanopic stimulation may therefore shift exposure along the steep part of this curve, leaving little additional benefit from near-complete blocking. Second, dual band-stop lenses also attenuated the long-wavelength band around 590 nm.

Melanopsin is a bistable photopigment, and light in this range has been proposed to influence its photoequilibrium and the responses of intrinsically photosensitive retinal ganglion cells [29]. Standard melanopic weighting [39], based on the short-wavelength action spectrum, does not capture this mechanism, so melanopic transmittance alone may underestimate the circadian contribution of the second band. This second band is therefore a distinctive feature of the design rather than an incidental property. Because both bands were attenuated together and the comparison with dark-orange lenses was not randomized, this trial cannot determine the contribution of each band; studies comparing single-band and dual-band filters at matched melanopic transmittance are needed to establish the specific role of the 570-600 nm band.

The study has several strengths. The within-participant design controlled for large inter-individual differences in melatonin secretion and habitual sleep timing. Participants used their own devices in their usual lighting environment, which captures the multi-source exposure of real evenings. Displays were set to maximum brightness, at which laptop screens typically reach about 100 to 400 cd/m² [54]; the lower mean luminance measured across the visual field (about 90 cd/m²) reflects the inclusion of the darker surroundings of the screen. Evening domestic lighting is also often bright enough to suppress melatonin [55]. All lens wear took place within a single 8-week window in September and October 2017, before the return to standard time, so that no clock change disturbed sleep-wake timing during the study. The inclusion of both a placebo and a positive control allowed the dual band-stop lenses to be benchmarked against no spectral attenuation and against the established broadband comparator. Physiological, actigraphic and subjective outcomes largely converged, and all randomized participants completed the three periods.

Several limitations should be considered. The main one is that dark-orange lenses were always worn in the third period, so comparisons involving the positive control are not randomized and cannot be fully separated from period effects or from the earlier sunset during Period 3, which always took place 4 weeks after Period 1, although bedtimes were kept within ±30 minutes of each participant’s habitual time throughout the study; subjective ratings increased across periods, whereas no period effect was detected for melatonin. Seven-day washouts were used to limit carryover between the randomized periods; L5 onset was slightly earlier in sequence BA (by 6 minutes), which may reflect carryover, but the effect of dual band-stop lenses was large in both sequences. The strongest inference therefore concerns the randomized comparison between dual band-stop and clear lenses.

Measurements had other constraints. There was no dim-light reference condition, so absolute melatonin suppression could not be quantified; dark-orange lenses served as a near-maximal filtering reference.

Melatonin was sampled on a single evening per period by participants at home, which captures the acute response but not night-to-night variability, and melatonin data were available for 50 of 56 participants. Evening light exposure was documented only as luminance and not spectrally, so the relative contributions of screens and room lighting could not be separated, and actigraphy estimates sleep timing and duration but not sleep architecture. Although participants were blinded to allocation, lens appearance could not be fully masked, particularly for dark-orange lenses; the absence of any subjective change with clear lenses nevertheless suggests limited expectancy effects. Visual experience was assessed with a study-specific questionnaire that has not been validated, and ratings for dark-orange lenses, always worn last, were missing for 4 participants.

Finally, the sample comprised healthy young adults with evening or intermediate chronotypes, which may limit generalizability to adolescents, older adults, shift workers or patients with insomnia or circadian rhythm sleep-wake disorders.

In conclusion, evening use of dual band-stop lenses under real-world domestic lighting preserved melatonin, advanced rest-activity timing and lengthened sleep compared with clear lenses, with melatonin effects similar to broadband dark-orange lenses and markedly better visual acceptability. Selective spectral filtering may offer a practical, source-independent way to limit the effects of evening light on sleep. Longer trials should test whether these benefits persist over weeks of use and extend to populations most exposed or most sensitive to evening light, such as adolescents and patients with delayed sleep-wake phase disorder, using gold-standard measures of circadian phase.

## Acknowledgments

The authors thank all participants for their time and commitment throughout the study, and Maxime Elbaz and Caroline Gauriau (Centre du Sommeil et de la Vigilance, Hôtel-Dieu, AP-HP, Paris, France) for their technical assistance.

## Author contributions

C.B., conceptualization, methodology, investigation, formal analysis, project administration, supervision, writing -original draft, and writing - review and editing; A.R. and J.D., investigation (participant recruitment and data collection), formal analysis, and writing -review and editing; D.L., conceptualization, supervision, writing -original draft, and writing -review and editing. All authors approved the final version of the manuscript.

## Disclosure statement

Financial Disclosure: C.B. is an employee of EssilorLuxottica, which developed and provided the lenses used in this study. The sponsor funded the conduct of the study at the investigators’ institution; A.R., J.D. and D.L. received no personal compensation from the sponsor and report no other financial relationships relevant to this work.

Non-financial Disclosure: none.

Preprint: this manuscript has been submitted to medRxiv; the DOI will be provided when available. Preliminary results were presented as abstracts at SLEEP 2019 (Sleep. 2019;42(Suppl 1):A20, abstract 0049) and at the ARVO 2019 Annual Meeting (Invest Ophthalmol Vis Sci. 2019;60(9):5269).

## Data availability

The data underlying this article will be shared on reasonable request to the corresponding author. The study protocol is available from the corresponding author on request.

## Supplementary material

*Dual band-stop eyewear targeting melanopsin preserves evening melatonin, advances sleep timing, and extends sleep: a randomized, placebo- and active-controlled crossover trial under real-world domestic lighting*

Coralie Barrau, Alexandre Rouen, Julie Dubois, Damien Léger

Contents: Supplementary Figure S1, Supplementary Figure S2, Supplementary Table S1.

**Supplementary Figure S1.**
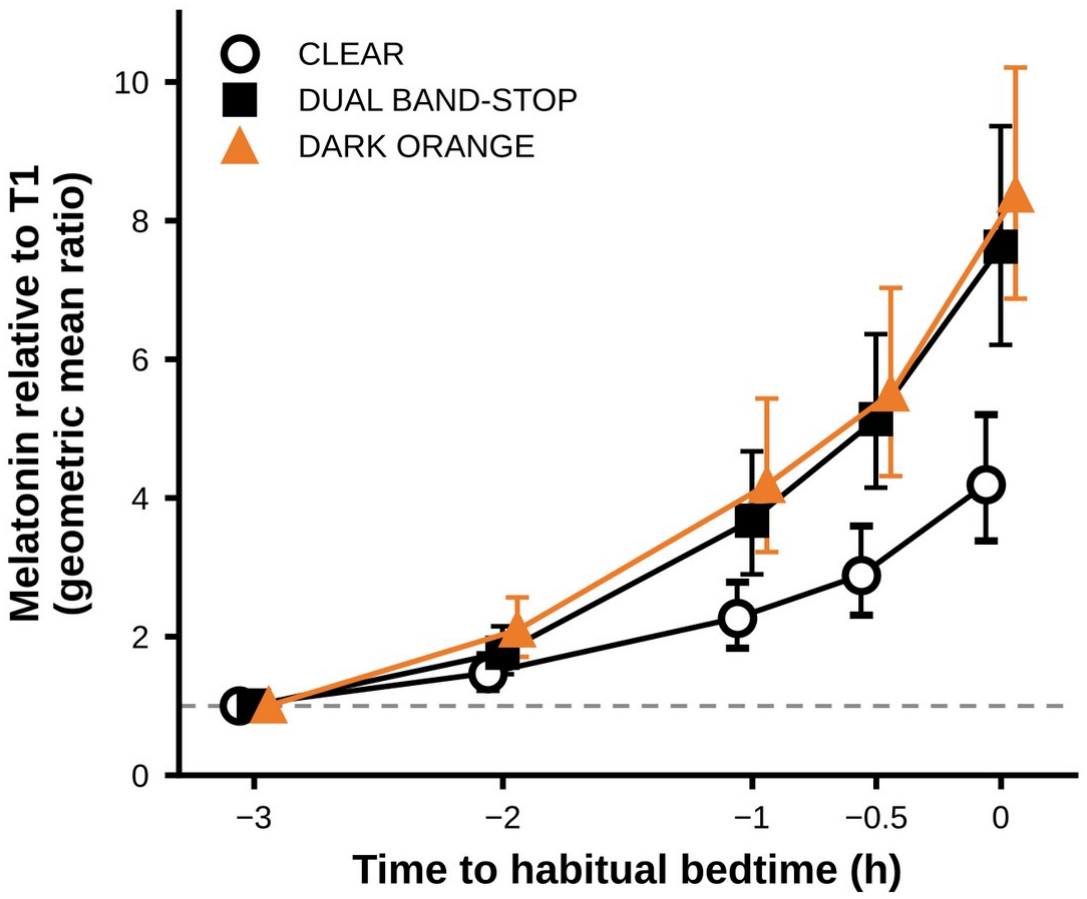
Evening salivary melatonin normalized to each participant’s baseline sample (T1, collected under a dark-orange overlay in all conditions) with clear, dual band-stop and dark-orange lenses (n = 50). Symbols show geometric means of the ratio to T1; error bars, 95% confidence intervals. Alt text: Line graph of melatonin expressed as a ratio to the baseline sample from 3 hours before bedtime to bedtime for the three lens conditions.

**Supplementary Figure S2.**
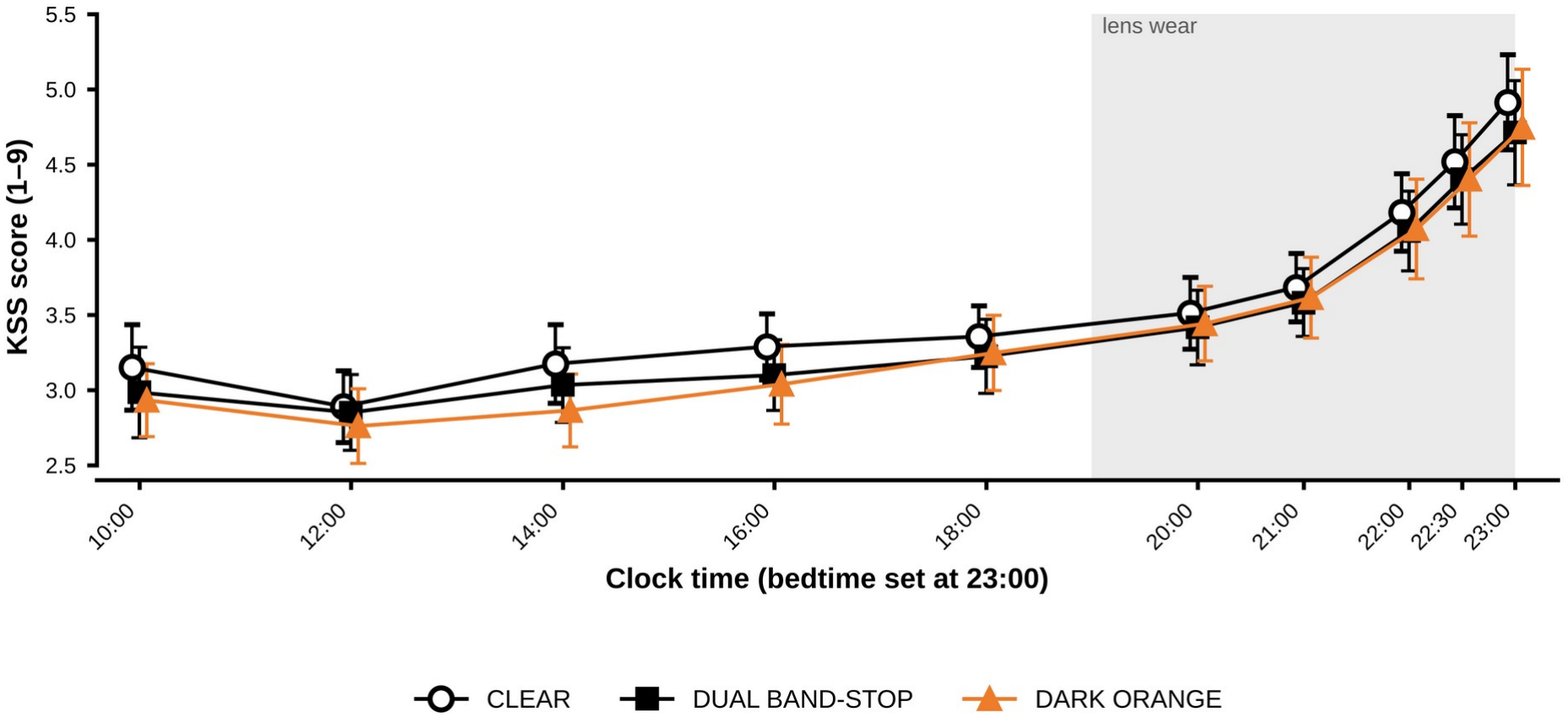
Subjective sleepiness across the day by optical condition (n = 56). Karolinska Sleepiness Scale scores (1 = extremely alert, 9 = very sleepy, fighting sleep) averaged over each 7-day period with clear (placebo), dual band-stop and dark-orange (positive control) lenses. Ratings were scheduled relative to each participant’s habitual bedtime and are plotted on a common clock scale with bedtime set at 23:00; ratings from 20:00 onwards fall within the 4-hour evening wear period. Symbols show means; error bars, 95% confidence intervals. Alt text: Line graph of mean Karolinska Sleepiness Scale scores with 95% confidence intervals at scheduled times across the day for the three conditions. Sleepiness rises towards bedtime and the three lines overlap.

**Supplementary Table S1.** Sensitivity analyses for bedtime melatonin (n = 50)

| **Analysis** | **n** | **Dual band-stop vs clear** | **Dark orange vs dual band-stop** |
|---|---|---|---|
| Primary analysis | 50 | 1.90 (1.66 to 2.18) | 1.04 (0.89 to 1.21) |
| Values at the 0.9 pg/mL sensitivity limit set to 0.45 pg/mL | 50 | 1.99 (1.70 to 2.32) | 1.05 (0.88 to 1.24) |
| Normalized to T1 (T5/T1 ratio) | 50 | 1.82 (1.55 to 2.13) | 1.08 (0.91 to 1.29) |
| Wilcoxon signed-rank (Holm p) | 50 | p < 0.001 | p = 0.77 |

Values are geometric mean ratios with 95% confidence intervals from linear mixed models adjusted for period and sequence, except for the Wilcoxon signed-rank test (Holm-adjusted p-values).

